# Mapping the role of GAD65-antibodies in temporal lobe epilepsy surgery: a systematic review and multicenter Italian cohort

**DOI:** 10.64898/2026.12.19.26370502

**Authors:** Di Giacomo Roberta, Burini Alessandra, Lanzante Maria, Barba Carmen, Ferri Lorenzo, Martinoni Matteo, Pelliccia Veronica, Andreetta Francesca, Battaglia Giulia, Biancheri Dalila, Bruschi Giulia, Callipo Fabio, Castana Laura, Cereda Giulia Sofia, de Curtis Marco, Del Sole Angelo, Di Vito Lidia, Didato Giuseppe, Doccini Viola, Doniselli Fabio Martino, Ferrario Rosalba, Giordano Flavio, Giovannelli Ginevra, Guerrini Renzo, Maccanti Giulia, Madeira Quintas Rui Miguel, Parente Annalisa, Pasini Elena, Pastori Chiara, Rizzi Michele, Sartori Ivana, Savoldi Anna Paola, Tassi Laura, Deleo Francesco, the Epilepsy Surgery Commission of the Italian League Against Epilepsy

**Affiliations:** Epilepsy Unit, Fondazione IRCCS Istituto Neurologico Carlo Besta, Milan, Italy. Full member of EpiCare ERN; Department of Medicine, Surgery and Neuroscience, University of Siena, Siena, Italy; Neurofarba Department, University of Florence, Florence, Italy; Neuroscience and Human Genetics Department, Meyer Children’s Hospital IRCCS, Florence, Italy; IRCCS Istituto delle Scienze Neurologiche di Bologna, Full Member of the ERN EpiCARE, Bologna; “Claudio Munari” Epilepsy Surgery Centre, GOM ASST Niguarda, Milan, Italy; Neuroimmunology and Neuromuscular Disease Unit, Fondazione IRCCS Istituto Neurologico Carlo Besta, Milan, Italy; Department of Health Sciences, University of Milan, Milan, Italy and Centro Diagnostico Italiano spa, Milano, Italy; Neuroradiology Unit, Fondazione IRCCS Istituto Neurologico Carlo Besta, Milan, Italy; Neurosurgery Unit, Fondazione IRCCS Istituto Neurologico Carlo Besta, Milan, Italy

## Abstract

**Background:** Resective surgery outcomes in GAD65 antibody-associated temporal lobe epilepsy (GAD-TLE) remain poorly defined due to sparse single-center data.

**Methods:** We conducted a PRISMA-compliant systematic review (PROSPERO: CRD420261401883) of surgically treated GAD-TLE patients and assembled a multicenter cohort through the Epilepsy Surgery Commission of the Italian League Against Epilepsy (LICE). Data were then analyzed separately.

**Results:** We collected 84 patients from the systematic review and 9 from LICE survey; 89% and 90% of the patients were females, respectively. In the systematic review, post-surgical favorable seizure outcome (Engel I/ILAE 1–2) was 15% with median seizure onset 22 years, median age at surgery 29 years, median follow-up 37 months. Associated autoimmune diseases were reported in 61% of patients with available data. GAD65-Ab positivity was known pre-operatively in 26% of patients. Hippocampal Sclerosis (HS) type 3 was overrepresented (12% of histopathology) and tissue inflammation was described in 50% of patients with histological data.

In the LICE cohort (median seizure onset 29 years, median age at surgery 36 years, follow-up 58 months), positive seizure outcome was reached in 44% of patients. Autoimmune comorbidity occurred in 56% of patients. GAD-Ab positivity was known pre-operatively in 33% of patients. HS type 3 represented 22% of histopathology and tissue inflammation was described only in 1 patient (11%). Cerebellar-ataxia and stiff-person syndrome have been reported in 8/84 patients of the systematic review and 2/9 patients of the LICE group. Besides GAD65-Ab positivity, neither cohort demonstrated other significant clinical, serological, or radiological predictors of surgical outcome.

**Conclusions:** Epilepsy surgery in GAD-TLE yields unsatisfactory seizure-freedom rates in both the literature and a retrospective Italian cohort compared to TLE patients at large. These results and low pre-operative antibody recognition reinforce the need for routine serological screening for GAD65-Ab especially in women with nonlesional TLE, onset in young adulthood and autoimmune comorbidities.

## Introduction

Autoimmune epilepsy has emerged as a distinct etiological category following the identification of neural autoantibodies in patients with seizures of previously unknown cause.^1^ Among these, antibodies targeting the 65-kDa isoform of glutamic acid decarboxylase (GAD65-Ab) represent the most commonly detected neural autoantibody in epilepsy populations, with a reported prevalence of approximately 2–4% across unselected epilepsy cohorts, rising to up to 9% in temporal lobe epilepsy (TLE) and up to 16% in drug-resistant focal epilepsy.^1–4^ GAD65 is a key intracellular enzyme catalyzing the conversion of glutamate to gamma-aminobutyric acid, the principal inhibitory neurotransmitter in the central nervous system. High GAD65-Ab titer is associated with a spectrum of neurological syndromes, including stiff-person syndrome, cerebellar ataxia, limbic encephalitis, and epilepsy, as well as with type 1 diabetes mellitus.^5–7^

Unlike encephalitis mediated by antibodies against neuronal surface antigens, the pathogenic role of GAD65-Ab remains debated, as the target antigen is intracellular.^8^ Recent neuropathological evidence suggests that cytotoxic CD8+ T-cell-mediated neuronal damage, rather than direct antibody-mediated complement attack, may represent the predominant mechanism of injury in GAD65-associated TLE (GAD-TLE).^9,10^

Accumulating clinical evidence supports the recognition of GAD-TLE as a distinct epilepsy syndrome. Compared to non-GAD TLE, GAD-TLE is characterized by a striking female predominance, onset in young adulthood, a high prevalence of autoimmune comorbidities and frequent bitemporal seizure onset in 20–53% of patients.^7,11,12,13^ A distinctive association with musicogenic seizures has been increasingly recognized in GAD-TLE cohorts, with reported prevalence ranging from 5% to 20%.^13–15^ Hippocampal sclerosis (HS) type 3 characterized by selective end-folium sclerosis is a common neuropathological findings in GAD-TLE surgical specimens compared to non-GAD TLE.^9,16,17^ GAD-TLE poses a significant diagnostic challenge, with only a minority of cases presenting with the typical subacute encephalitic onset; it is rarely associated to neoplasms, in contrast to the high tumor association rates observed in other antibody-mediated encephalitides.^6,7,9^ A further layer of complexity is that the clinical significance of GAD65-Ab titers remains poorly understood: although high titers (>20 nmol/L or >2000 U/mL) are considered diagnostically relevant, antibody levels poorly correlate with disease severity, seizure frequency, or response to immunotherapy; moreover substantial titer reductions following treatment do not reliably translate into seizure improvement.^4,18–21^ The therapeutic approach also results challenging. Seizures are typically drug-resistant, and response to immunotherapy remains limited compared to encephalitis associated with neuronal surface antibodies.^9,18,19,22,23^ Surgical series consistently report seizure-freedom rates substantially lower than the 60-80% reported in TLE.^7,9,23,24^ The frequent multifocality of seizures in GAD-TLE often precludes surgical candidacy altogether, with contralateral temporal lobe seizures possibly emerging after resection.^7,11,13^ Additionally, available data on surgical outcomes derive exclusively from small, single-center case series. Many published reports lack detailed information on pre-surgical evaluation, including scalp and invasive EEG, advanced neuroimaging, PET, and histopathology, making it difficult to identify reliable predictors of surgical outcome. Serological GAD65-Ab testing is not routinely performed during pre-surgical evaluation, and an unknown proportion of surgical candidates may harbor unrecognized autoimmune etiologies.^2,25,26^

The aim of this study is (1) to perform a systematic review, collecting individual patient-level data on epilepsy surgery outcomes in patients with GAD-TLE; and (2) to report on a retrospective multicenter Italian cohort of surgically treated patients with GAD-TLE.

## Materials and methods

The study comprises a systematic review of the published literature on epilepsy surgery outcomes and clinical, serological, or radiological predictors in patients with GAD65 antibodies, and a retrospective multicenter Italian cohort study collected through the Commission of Epilepsy Surgery of the Italian League Against Epilepsy (LICE). The systematic review was conducted in accordance with the Preferred Reporting Items for Systematic Reviews and Meta-Analyses (PRISMA) 2020 guidelines.^27^ The study protocol was registered on PROSPERO (registration number: CRD420261401883) and the cohorts were analyzed separately as planned.

### Systematic Literature Review

#### Search Strategy

A comprehensive literature search was performed across five electronic databases — PubMed (MEDLINE), Scopus, Embase, Web of Science (Core Collection), and Google Scholar — covering the period from 1988, the year GAD65 was first identified as an autoantigen,^28^ to May 31, 2026. An updated search will be conducted in September 2026 to capture any additional publications. The search strategy combines terms related to three key concepts: (1) epilepsy or seizures, (2) GAD65 antibodies or glutamic acid decarboxylase, and (3) surgical treatment. Both free-text terms (title/abstract) and controlled vocabulary (MeSH terms) were used. The full search strings for each database are provided in Supplementary Material 1. Reference lists of included articles and relevant reviews were hand-searched to identify additional eligible studies.

#### Eligibility Criteria

We included studies that reported individual-level data on patients with GAD-TLE who underwent epilepsy surgery. The minimum required data for inclusion were: (1) confirmed GAD65-Ab positivity (serum and/or cerebrospinal fluid), and (2) post-surgical seizure outcome. No restrictions were applied regarding patient age, antibody titer, or study design. Case reports, case series, and conference abstracts were included, given the scarcity of studies reporting individual-level data in this population. Studies were excluded if they: (1) were not published in English; (2) reported no individual patient-level information; (3) included patients who underwent hemispheric procedures rather than focal resective surgery; (4) included patients with coexisting structural or genetic etiologies unrelated to GAD65 autoimmunity or genetic etiology; or (5) reported duplicate patient data already captured from another publication. In cases of overlapping cohorts across multiple publications, the most comprehensive report was retained.

#### Study Selection and Data Extraction

All retrieved records were imported into Rayyan^29^ for systematic screening. After removal of duplicates, titles and abstracts were independently screened by two reviewers (R.D.G. and A.B.). Full-text articles of potentially eligible records were subsequently assessed for inclusion by the same two reviewers. Disagreements at any stage were resolved through discussion with a third reviewer (M.L.).

Data were extracted manually onto a standardized Excel spreadsheet by two independent reviewers (R.D.G and M.L.). For each included patient, the raw data extracted from the selected studies are available in Supplementary material 2.

#### Quality Assessment

Methodological quality of included studies was assessed using two complementary tools: the Newcastle-Ottawa Scale (NOS) for cohort studies and case-control studies, and the Joanna Briggs Institute (JBI) Critical Appraisal Checklist for case reports and case series. Quality assessment was performed independently by two reviewers (A.B. and M.L.), with discrepancies resolved by consensus.

### Italian Multicenter Cohort

#### Study Design and Patient Selection

A retrospective multicenter study was conducted through the Commission of Epilepsy Surgery of the LICE. Four out of 9 centers of the Commission contributed patient data: Neurological Institute “C. Besta” IRCCS (Milan), “C. Munari” Epilepsy Surgery Centre (Milan), Meyer Children’s Hospital IRCCS (Florence), and Institute of Neurological Sciences Bellaria IRCCS (Bologna). Clinical data were collected retrospectively from medical records spanning the last 20 years of epilepsy surgery activity at participating centers. Given the retrospective nature of the study, written informed consent was obtained for the surgical procedure and to use brain surgical specimens and clinical data for research purposes, in compliance with institutional and national ethical guidelines (local ethics committee EpiBesta protocol n.83, 14-04-2021). Patients were included if they had: (1) a diagnosis of TLE, (2) documented GAD65-Ab positivity (serum and/or CSF) revealed either before or after surgery, and (3) undergone focal resective epilepsy surgery at one of the participating centers. No restrictions were applied regarding age, antibody titer, or timing of GAD65-Ab detection relative to surgery. A total of 9 patients met the inclusion criteria. Data was entered into a shared, pseudoanonymized database using a standardized data collection form. The variables and results collected are shown in Supplementary material 3.

#### Statistical analysis

In both datasets, surgery outcome is classified as positive when a patient was described as seizure-free or Engel class I or ILAE class 1-2, and negative in all other cases. Continuous and ordinal variables are expressed as median, range, 25^th^ and 75^th^ percentiles and compared between the seizure free and non-seizure free group using the Mann-Whitney U test. Categorical variables are expressed as counts and percentages. Contingency table analysis was used to evaluate the associations between categorical variables, with the independence of the rows and columns being tested by means of Fisher’s exact test. Publication bias and small-study effects were visually assessed using a funnel plot, in which the log odds ratio of each study was plotted against its standard error. All analyses were performed using R version 4.5.1 (2025-06-13). Statistical significance was set at p<0.05.

## Results

### Systematic Literature Review

The systematic search yielded 753 records, with 376 duplicates. After screening titles, abstracts, and full texts according to PRISMA guidelines, 28 studies^6,9,11,16,17,19,23,25,30–49^ met the inclusion criteria, contributing to a total pooled cohort of 84 GAD65-Ab positive patients who underwent resective epilepsy surgery (Prisma flow-chart, Supplementary Material 1). The funnel plot for post-surgical outcome reveals a clustering of studies in the high standard error range, consistent with a dataset composed mainly of small case series without high-powered index studies (Figure 1).

**Figure 1.**
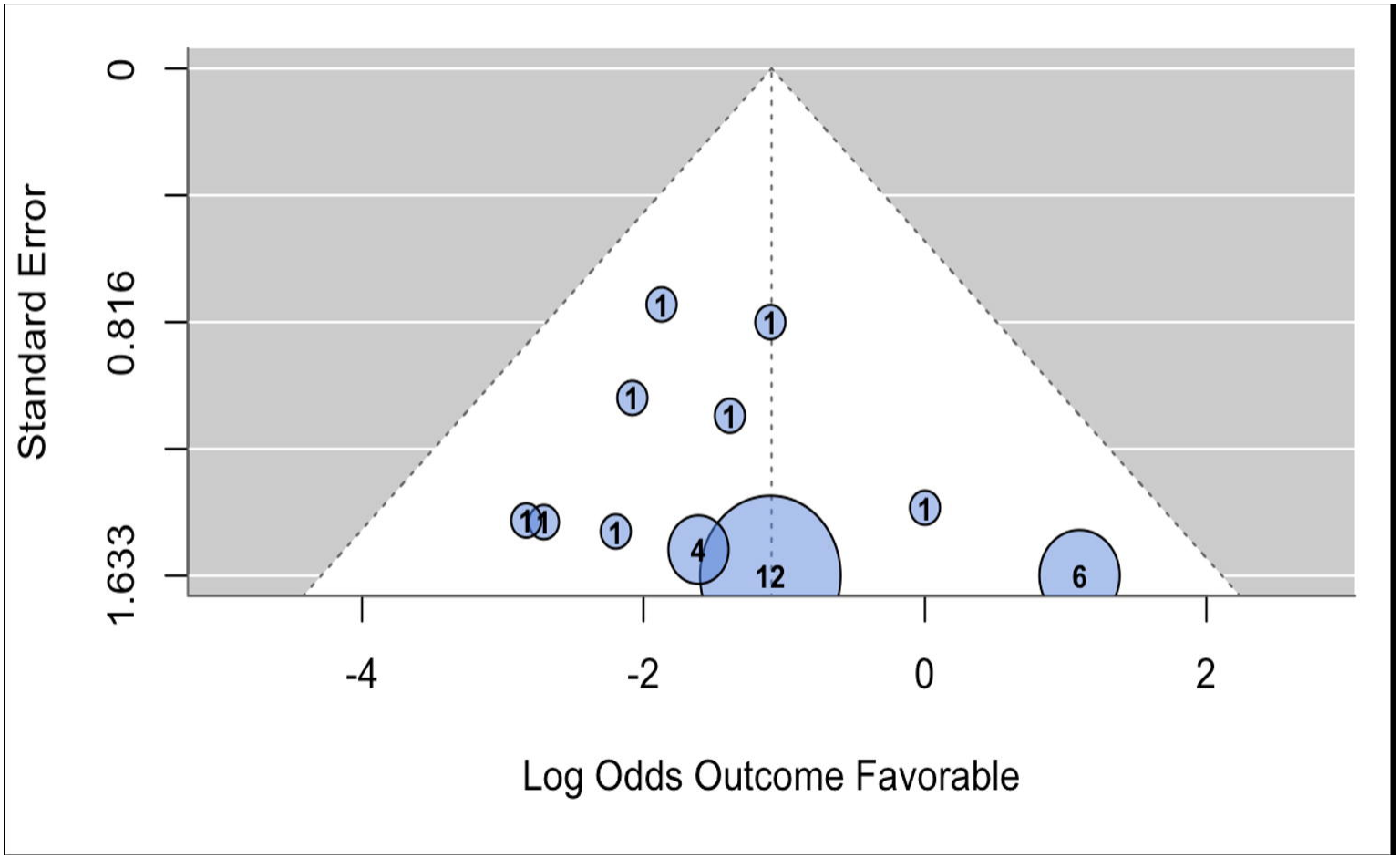
Funnel plot for the assessment of publication bias and small-study effects. Log odds ratio of a favorable outcome plotted against standard error. Numbers inside the circles indicate the number of overlapping studies at each coordinate point. The vertical dotted line denotes the overall pooled effect size, and the diagonal dashed lines represent the expected 95% confidence bounds.

Median age at epilepsy onset was 22 years (range 2-46); 90% were female (53 out of 59 patient-available, PA), median age at surgery was 29 years (range 8-65). The median of epilepsy duration before surgery was 8 years (range 0-61 years). Associated autoimmune diseases were reported in 28 out of 46 PA (61%) from the pooled literature cohort, most commonly autoimmune thyroiditis (n=11) and type 1 diabetes mellitus (n=17). Another autoimmune neurological manifestation associated with GAD65-Ab, like cerebellar-ataxia and stiff-person syndrome, has been reported in 8 out of 45 PA (18%). Antibody testing methodology across studies was highly heterogeneous (e.g., RIA, ELISA, CBA, immunoblot/tissue-based assays, and dilution-based titration), resulting in poor cross-study comparability of titers and cut-offs; many reports either provided only qualitative seropositivity or omitted the assay and titration method, limiting interpretation of the literature on this aspect. However, for the 47 PA, no correlation among surgery outcome and GAD65-Ab titre (using Elisa >2000 IU/ml and RIA >20 nmol/L as high titre) was found. Prior knowledge of GAD65-Ab status before surgery was explicitly documented in 22 published cases. Seizures were mainly described as focal with temporal or temporal plus semiology associated with preserved or impaired consciousness (37 PA), with progression to bilateral tonic-clonic seizures reported in 10/37 (27%). Before surgery, bilateral asynchronous seizure onset was stated in 15 out of 84 patients (18%). Musicogenic seizures were not reported. History of status epilepticus was documented in 4 patients. MRI abnormalities (e.g., HS or mediotemporal swelling and hyperintensity) were present in 56 out of 67 PA (84%); three patients had fronto-temporal hyperintensity (supplementary material 2). Before surgery, bilateral MRI alterations were shown by 14/67 (21%) patients, and post-surgery contralateral temporal seizures were reported in 5 patients. Median follow-up duration across published studies was 37 months (range 6-235). Temporal lobe resections accounted for 90.1% of cases (64 out of 71 PA). Procedures performed included standard antero-mesial temporal lobectomy (n=36), selective amygdalohippocampectomy (n=28), and others (n=7). Histological evaluation revealed HS type 1 of patients (n=6), HS type 3 (n=9), non-specific HS (n=8), and other findings (FCDIIIa, gliosis, inflammation, neurodegeneration; n=37). Astrogliosis, microglial activation and lymphocytic T-cell infiltration were described in 30 patients (50% of patients with histological data). Disease duration data were available for 50 of 84 cases. In the systematic review, although patients with ≥6 years of disease duration showed a higher rate of seizure freedom than those with <6 years (20.7% vs 4.8%), the difference was not statistically significant (p = 0.22, Fisher’s exact test) (Figure 2) and tissue inflammation was observed even in patients with disease durations exceeding 20 years (Figure 3). At last available follow-up, seizure freedom (Engel Class I or ILAE Class 1-2) was reported in 13/84 patients (15%), unfavorable outcome in 71/84 patients (85%). Peri-operative or post-operative immunotherapy was documented in 43 out of 60 PA cases (72%). Concerning cognitive outcome, presurgical data were available only for 14 patients, 10 of them with variable deficit; a worsening was recorded in 10 out of 11 PA in the follow-up.

**Figure 2.**
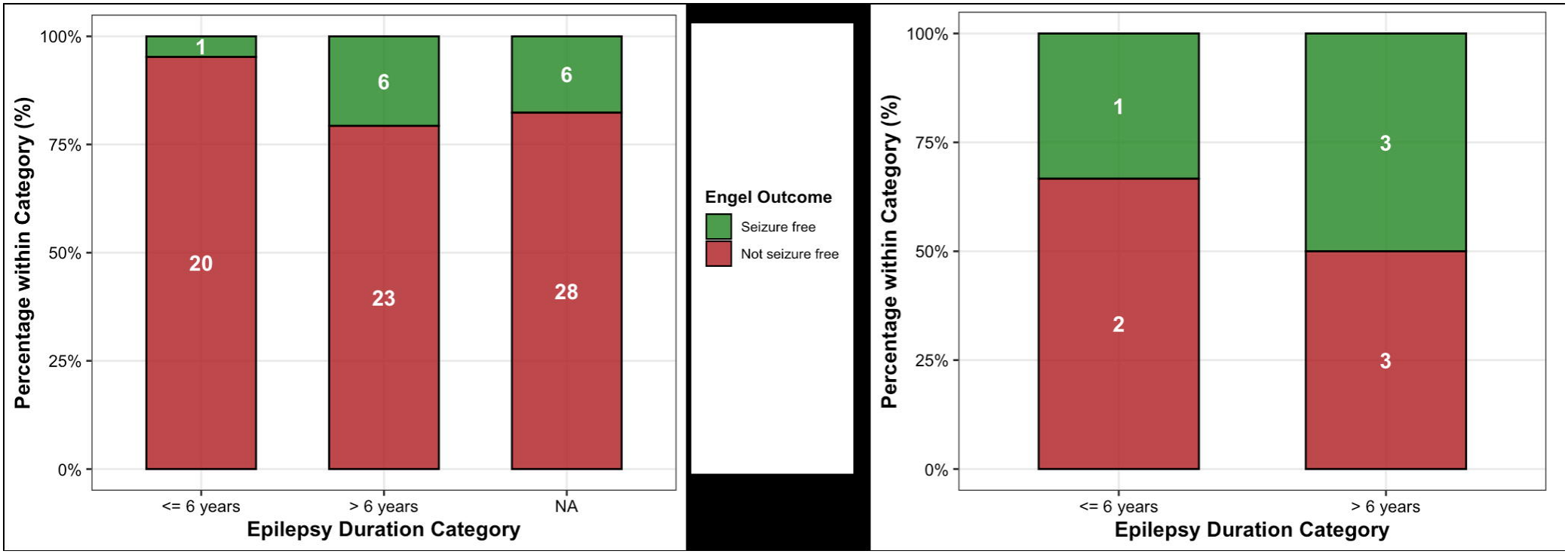
Epilepsy duration according seizure outcome in published studies. Percentage of seizure-free (green) and non-seizure-free (red) patients across disease duration categories. Absolute patient numbers are displayed within each bar. Left: Systematic literature review; Right: Italian multicenter cohort. (NA = Not Available).

**Figure 3.**
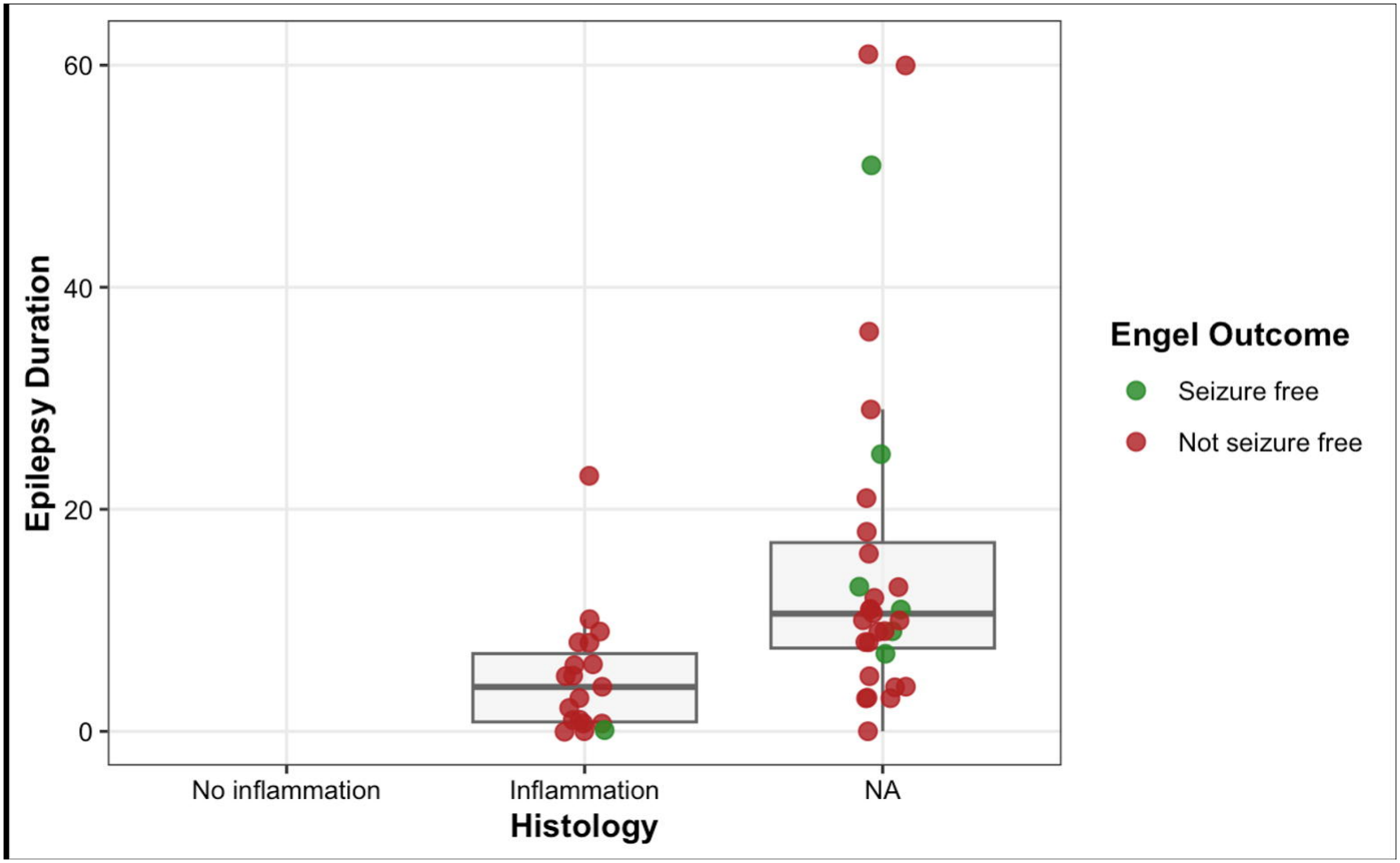
Presence of reported inflammation in the systematic literature review. Distribution of epilepsy duration (years) across histological inflammation subgroups (Inflammation vs NA). Individual patient points are color-coded by Engel outcome (green = seizure-free; red = not seizure-free). Horizontal lines indicate median values and boxes denote the interquartile range. The "No inflammation" group is empty as disease duration was not reported for non-inflamed cases in the literature. (NA = Not Available).

Before and/or after surgery, 35 and 26 patients respectively received first line (immunoglobulins, plasmapheresis, steroids) and second line treatments (e.g., rituximab, cyclophosphamide, natalizumab) with variable schedules. No significant correlations were found between surgical outcome and all clinical, radiological, histological and laboratory findings (Table 1). We omitted the analysis of history of neoplasm, family history, time to relapse, brain FDG-PET, stereo-EEG, and CSF GAD65-Ab assays, as the high proportion of missing data would render any evaluation uninformative. Complete extracted data at individual-level are shown on Supplementary material 2. Percentage and median were calculated for patient-available.

**TABLE 1.** Systematic Review: Correlations among surgery outcomes and clinical findings. n = number of patients; F = female; M = male; Y = yes; N = no; SPS = stiff-person syndrome; Q = quartile; H = high titre; L = low titre; MRI: magnetic resonance imaging; SAH = selective amygdalohippocampectomy; AMTL = antero-mesial temporal lobectomy; HS = hippocampal sclerosis

|  | **Favorable** | **Unfavorable** |  |  |
|---|---|---|---|---|
| **Sex, n. F/M** | 7 F - 2 M | 46 F - 4 M | 59/84 | p = 0.224 |
| **Age at epilepsy onset**<br>median [Q25-75] | 20.5 years [17.5-25.2] | 22 years [15-26] | 55/84 | p = 0.729 |
| **Age at surgery**<br>median years [Q25-75] | 34.1 years [29-44.5] | 29 years [21-35.3] | 51/84 | p = 0.135 |
| **Epilepsy duration**<br>median years [Q25-75] | 11 years [8-19] | 8 years [3-11] | 50/84 | p =0.218 |
| **Thyroid disease** | 3 Y - 2 N | 8 Y - 17 N | 30/84 | p = 0.327 |
| **Type 1 mellitus diabetes** | 3 Y - 2 N | 14 Y - 17 N | 36/84 | p = 0.650 |
| **Others autoimmune comorbidities**: celiac disease, rheumatoid arthritis etc. | 1 Y - 2 N | 4 Y - 16 N | 23/84 | p = 0.539 |
| **GAD65 comorbidities: cerebellar ataxia** | 1 Y - 2 N | 1 Y - 17 N | 20/84 | p = 0.271 |
| **GAD65 comorbidities:**<br>**SPS** | 1 Y - 2 N | 5 Y - 17 N | 25/84 | p = 1 |
| **GAD65-Ab titre** | 4 (H), 0 (L) | 25 (H), 1 (L) | 30/84 | p = 1 |
| **Bilateral seizures’ onset** | 2 Y - 2 N | 13 Y - 10 N | 27/84 | p = 1 |
| **MRI altered** | 10 Y - 1 N | 46 Y - 10 N | 67/84 | p = 0.676 |
| **MRI general** |  |  | 67/84 | p = 0.652 |
| - normal MRI | 1 | 11 | - |  |
| - monolateral | 7 | 32 | - |  |
| - bilateral | 1 | 14 | - |  |
| - unknown side | 2 | 8 | - |  |
| - unknown MRI | 2 | 15 | - |  |
| **Immunotherapy performed** | 6 Y - 3 N | 37 Y -14 N | 60/84 | p = 0.703 |
| - first line | 5 | 30 | - | p = 1 |
| - second line | 3 | 23 | - | p = 1 |
| **Histological findings** |  |  | 60/84 | p = 0.117 |
| - HS1 | 1 | 5 | - |  |
| - HS3 | 3 | 6 | - |  |
| - Unspecified HS | 0 | 8 | - |  |
| - Others | 3 | 34 | - |  |
| - Unknown | 6 | 18 | - |  |
| **Inflammation** | 2 Y - 1 N | 28 Y - 0 N | 31/84 | p = 0.097 |
| **Surgical approach** |  |  | 71/84 | p = 0.650 |
| - Temporal polectomy | 0 | 1 | - |  |
| - SAH | 5 | 23 | - |  |
| - AMTL | 4 | 32 | - |  |
| - Temporal plus | 1 | 5 | - |  |
| - Unknown | 3 | 10 | - |  |

### Italian Multicenter Cohort

A total of 9 patients from 4 Italian tertiary epilepsy centers were included. Median age at onset was 29 years (range 11-40). Eight out of 9 patients (89%) were female. Median age at surgery was 36 years (range 17-49), duration of epilepsy prior to surgery was 11 years (range 4-19). Systemic or organ-specific autoimmune comorbidities were identified in 5/9 patients (56%), type 1 diabetes mellitus in 2/9 (22%), autoimmune thyroiditis in 4/9 (44%), and other autoimmune conditions in 2/9 patients. Four out of 9 patients had a family history of autoimmune diseases. Serum GAD65-Ab titers were high in 7/9 patients. Intrathecal synthesis of antibodies or cerebrospinal fluid serum positivity was demonstrated in 4/9 tested cases. Knowledge of GAD65-Ab positivity was established prior to surgery in 3 patients and post to surgery in 6 out of 9 patients.

All patients underwent high-resolution MRI, which was non-lesional in 4/9 (44%) cases and showed unilateral HS or T2-FLAIR signal alterations limited to the temporal lobe in 5/9 (56%) cases. In all but one of the patients, the FDG-PET showed unilateral hypometabolism limited to the temporal lobe.

All patients were drug-resistant on a median of 5 (range 2-13) antiseizure medications, and none received preoperative immunotherapy. The primary semiology consisted of focal seizures with preserved or impaired consciousness (2 and 7 patients, respectively). Electro-clinical semiology was suggestive of unilateral temporal lobe onset in all patients. Additionally, peculiar findings were present in 5 patients: i.e. horripilation was present in 2/9 patients (22%) and musicogenic seizures were described in 3/9 (33%). Focal to bilateral tonic-clonic seizures occurred in 2/9 cases (22%). The concordance of anatomo-electro-clinical data and the indication for epilepsy surgery in each patient were assessed through multidisciplinary case discussion at the participating center.

Standard antero-mesial temporal lobectomy was performed in all patients. Histological evaluation revealed HS type 1 (n=3), HS type 3 (n=2), and other findings (FCDIIIa, gliosis; n=4). Astrogliosis, total of patients microglial activation, and lymphocytic T-cell infiltration were clearly described only in 1 patient (11%). Four out of 9 (44%) patients achieved positive seizure outcome at last follow-up with a median post-surgical follow-up of 58 months (range 36-85). The distribution was: Engel class Ia in 2 patients (22%), Engel Ib in 2 patients (22%), Engel II in 2 patients (22%), Engel III in 1 patient (11%), Engel IV in 2 patients (22%). The median time of seizure relapse was 24 months (range 4-39), and seizure semiology was different from preoperative one in 5 patients. Three out of 9 patients exhibited stable cognitive function at last follow-up, while 5/9 showed postoperative decline and 1/9 cognitive improvement. Postoperatively, 2 patients (22%) developed cerebellar ataxia attributable to anti-GAD autoimmunity. Four out of 9 (44%) received postoperative immunotherapy that was significantly associated with persistent seizures (p = 0.047); however, this finding is subject to confounding by indication, as treatment was initiated exclusively as a rescue strategy in patients with persistent post-surgical seizures, while seizure-free patients remained untreated. No other significant correlations were found between surgical outcomes and clinical, radiological, and laboratory findings (Table 2 and Fig. 2) similarly to the findings of the systematic review cohort. Complete data at individual-level are shown in Supplementary material 3, including antecedents, EEG, and cognitive findings.

**TABLE 2.** Italian Multicenter Cohort of LICE: Correlations among surgery outcomes and clinical findings. n = number of patients; F = female; M = male; Y = yes; N = no; SPS=stiff-person syndrome; Q = quartile; H = high titre; L = low titre; MRI: magnetic resonance imaging; SAH= selective amygdalohippocampectomy; AMTL = antero-mesial temporal lobectomy; HS = hippocampal sclerosis In bold p value statistically significant.

|  | **Favorable (4 patients)** | **Unfavorable (5 patients)** |  |  |
|---|---|---|---|---|
| **Sex, n. F/M** | 3 F - 1 M | 5 F - 0 M | 9/9 | p = 0.444 |
| **Age at epilepsy onset**<br>median [Q25-75] | 25.5 years [20.2-31.8] | 29 years [22-30] | 9/9 | p = 1 |
| **Age at surgery**<br>median years [Q25-75] | 38.5 years [32-45] | 36 years [28-42] | 9/9 | p = 0.730 |
| **Epilepsy duration**<br>median years [Q25-75] | 12.5 years [9.3-15.3] | 7 years [6-11] | 9/9 | p =0.4587 |
| **Thyroid disease** | 1 Y - 3 N | 3 Y - 2 N | 9/9 | p = 0.523 |
| **Type 1 mellitus diabetes** | 2 Y - 2 N | 0 Y - 5 N | 9/9 | p = 0.167 |
| **Others autoimmune comorbidities**: celiac disease, pernicious anemia | 0 Y - 4 N | 2 Y - 3 N | 9/9 | p = 0.444 |
| **GAD65 comorbidities: cerebellar ataxia** | 0 Y - 4 N | 2 Y - 3 N | 9/9 | p = 0.444 |
| **GAD65-Ab titre** | 2 H, 2 L | 5 H, 0 L | 9/9 | p = 0.167 |
| **MRI** |  |  | 9/9 | p = 1 |
| - normal MRI | 2 | 2 |  | - |
| - monolateral | 2 | 3 |  | - |
| - bilateral | 0 | 0 |  | - |
| **Immunotherapy performed** | 0 Y - 4 N | 4 Y - 1 N | 9/9 | ***p = 0.047*** |
| - first line | 0 | 4 |  | ***p = 0.048*** |
| - second line | 0 | 2 |  | p= 0.444 |
| **Histological findings** |  |  | 9/9 | p = 0.714 |
| - HS1 | 2 | 1 |  | - |
| - HS3 | 1 | 1 |  | - |
| - Unspecified HS | 0 | 0 |  | - |
| - Others | 1 | 3 |  | - |
| **Inflammation** | 0 Y - 4 N | 1 Y - 4 N | 9/9 | p = 1 |
| **Surgical approach** |  |  | 9/9 | - |
| - AMTL | 4 | 5 |  |  |

## Discussion

This study represents the largest pooled dataset of patients with GAD65-Ab TLE who underwent resective epilepsy surgery, combining a systematic review of the published literature with a multicenter Italian cohort, for a total of 93 operated patients. The main findings are the unsatisfactory post-surgical outcome of epilepsy surgery in GAD-TLE (15% seizure-free patients from systematic review, 44% from LICE group) and the absence of any clinical factor able to stratify patients in relation to seizure outcome during the pre-surgical evaluation. These results are in stark contrast to the 65-80% seizure-freedom rates consistently reported in TLE at large^50–54^ and extend the limited evidence from prior single-center series.^9,11,23^ The poor surgical prognosis observed in this cohort is consistent across both the systematic review and the Italian LICE group. Zhao-Fleming et al. (2024)^23^ reported a favorable outcome (Engel I–II) in only 33.3% of nine resected patients, with only one patient seizure-free at last follow-up. Rada et al. (2025)^11^ found postoperative seizure freedom in 25% of operated GAD-TLE patients, compared to 50% in a matched non-GAD control group. Tröscher et al. (2023)^9^ reported that only 2 of 15 surgically treated GAD-TLE patients became seizure-free. These findings have direct implications for clinical decision-making. While epilepsy surgery remains the gold standard treatment for drug-resistant TLE, the present data indicate that this favorable risk-benefit ratio does not apply to GAD-TLE patients. Moreover, the present work highlights the challenges in identifying prognostic factors that could guide clinical decisions. The decision to proceed with surgery in this population should therefore be approached with considerable caution, and patients must be thoroughly informed about the substantially lower likelihood of seizure freedom compared to patients with TLE at large. These data confirm that surgical decision-making in epilepsy requires not only a precise localizing diagnosis but also a full clinical evaluation.

Several pathophysiological and clinical features of GAD-TLE may explain the poor surgical outcomes. First, the frequent bitemporal^11,13^ or temporal plus^55^ involvement, observed in 20-53% of GAD-TLE patients in the literature and confirmed in the Italian cohort, suggests that the epileptogenic process is not confined to a single temporal lobe, therefore questioning the rationale for unilateral resective surgery. In systematic cases, contralateral temporal seizure onset emerged after surgery in 5 out of 84 patients, 15 patients already had bitemporal epilepsy before surgery and brain MRI showed bilateral alterations in 15/84 patients.

Second, GAD-TLE immunopathology differs fundamentally from structural TLE at large. Tröscher et al. (2023)^9^ hypothesized that GAD-TLE is characterized by an early active inflammatory condition (≤6 years from onset) with CD8+ cytotoxic T-cell-mediated neuronal destruction, followed by a later immunologically quiescent stage in which seizures persist due to irreversible structural damage. This proposed biphasic model has critical implications: surgery performed during the early inflammatory phase may fail because the autoimmune process continues in the residual tissue, while surgery performed in the late phase addresses the structural sequelae but cannot reverse the already established widespread network damage. Furthermore, combining data from all published studies, we found that even after 6 years, postsurgical brain samples may show signs of inflammation (Figure 2 and 3) and we found no significant differences in cases with short and long disease duration.

Third, the neuropathological substrate in GAD-TLE differs from classical TLE. HS type 3, which is rare in non-GAD TLE (approximately 1–4% of surgical HS specimens),^51^ was highly represented in the pooled cohort (approximately 12% of cases with available histopathology).^9,16^ Although a recent meta-analysis found no significant difference in seizure outcomes between HS subtypes, the overrepresentation of HS type 3 in GAD-TLE may reflect a distinct pattern of neuronal vulnerability driven by the autoimmune process rather than the typical mechanisms of mesial temporal sclerosis.^56^ Supporting an active immune-mediated process within the resected tissue, astrogliosis, microglial activation and lymphocytic T-cell infiltration were described in 50% of GAD-TLE in systematic review.

### GAD-TLE as a "hidden" etiology

GAD65-Ab positivity was known prior to surgery in only a minority of patients (25/93) in the pooled dataset. This means that the majority of patients underwent surgery without awareness of the underlying autoimmune insult, for comprehensive presurgical counseling. This observation aligns with the broader concern raised by Steriade et al. (2021)^2^ that autoantibody testing is not routinely performed during pre-surgical evaluation. GAD-TLE rarely presents with the classic subacute encephalitic phenotype or as a paraneoplastic disease. The typical GAD-TLE patient presents with chronic drug-resistant TLE, often with HS on MRI, making the clinical picture hardly distinguishable from classical TLE without specific antibody testing^7,9,11,23,57^ even that some red flags emerge, i.e., female sex, autoimmune comorbidity, and bilateral or multifocal semiology.

### Cognitive outcomes

The analysis of cognitive oucome derive from a very low number of patients. However, cognitive deterioration after surgery was observed more often than stability and improvement in both literature and LICE cohort. While cognitive decline may be a risk of temporal lobe surgery in general,^58–60^ the higher rate observed in the LICE group, where comprehensive neuropsychological data were systematically collected, raises the possibility that cognitive outcomes in GAD-TLE may be underreported in the literature. Joubert et al. (2020)^61^ reported progressive cognitive deterioration in 69% of not operated GAD-TLE patients at long-term follow-up, suggesting that cognitive decline in this population may be driven not only by surgical intervention but also by the ongoing autoimmune process itself. Rada et al. (2025)^11^ reported that verbal memory performance in GAD-TLE patients remained largely stable over the disease course, but formal neuropsychological assessment was not consistently performed across studies. The risk of cognitive deterioration independently from the intervention adds another dimension to the risk-benefit analysis of surgery in this population and warrants explicit discussion during pre-surgical counseling.

### Immunotherapy

Immunomodulatory treatment was administered in 47 of 93 patients in the pooled dataset, with highly variable timing, protocols, and outcomes. The limited and inconsistent response to immunotherapy in GAD-TLE is well documented^6,11^ and likely reflects predominantly T-cell-mediated pathogenesis.^8^ Nevertheless, the present data are not conclusive regarding the optimal sequencing of immunotherapy relative to surgery.

### Limitations

This study has several important limitations. First, the systematic review component is constrained by the inherent limitations of the included studies: most of them are small, retrospective case series or case reports with substantial missing data (Figure 1). Many key variables, including detailed pre-surgical evaluation data, PET findings, invasive EEG results, and histopathological classification, were unavailable for a large proportion of patients, precluding a robust analysis of prognostic factors for surgical outcome. Second, the LICE epilepsy surgery group, while providing comprehensive and standardized data, includes only 9 patients. Third, patients included in this study were tested for GAD65-Ab, either before or after surgery. Although clinically unlikely, the theoretical possibility of incidental de novo GAD seropositivity occurring independently in a patient with primary non-autoimmune TLE cannot be entirely ruled out. Fourth, patients with unrecognized GAD65-Ab positivity who underwent surgery and achieved favorable outcomes would not be captured, potentially inflating the association between GAD65-Ab and poor surgical outcome. Finally, the heterogeneity of immunotherapy protocols, antibody titer thresholds, and outcome reporting across studies limits the comparability of results.

## Conclusions

Despite these limitations, the present study provides the clearest available evidence that epilepsy surgery in GAD-TLE is associated with unsatisfactory seizure-freedom rate in most cases. This finding should directly inform the pre-surgical counseling process: patients with known GAD65-Ab positivity who are being considered for surgery must be explicitly informed that the expected probability of seizure freedom is considerably lower compared to TLE surgery at large. In case the decision is made to proceed with surgery, the procedure should be limited to those without signs of the presence of an active inflammation and only in the presence of a clearly lateralized, unilateral epileptogenic zone; in addition, expectations must be appropriately managed owing the risk of postoperative contralateral seizure recurrences.

In general, there is a strong rationale for incorporating serological GAD65-Ab testing into the routine pre-surgical evaluation of patients with drug-resistant TLE, particularly in the following clinical scenarios: (1) non lesional TLE or TLE with HS without another structural etiology; (2) presence of autoimmune comorbidities or family history for autoimmune disorder, especially type 1 diabetes mellitus and thyroiditis; (3) female sex with epilepsy onset in young adulthood (even though the range of epilepsy onset was very wide: from 2 to 46 years in the present study); (4) musicogenic seizures; (5) temporal plus semiology; (6) evidence of bitemporal seizure onset or bilateral MRI abnormalities.

Equally important, GAD65-Ab testing should be considered in the post-operative follow-up of patients with unfavorable surgical outcomes and/or histopathological findings of HS type 3 or inflammatory infiltrates. The identification of GAD65-Ab positivity may redirect the therapeutic strategy toward immunotherapy, guide anti-seizure medication choice,^37^ and prompt monitoring for additional GAD-related neurological or systemic manifestations, especially given the availability of new disease-modifying therapies.^12,62^

Future priorities include multicenter prospective studies of GAD-TLE patients to identify reliable prognostic factors, alongside systematic post-operative antibody testing across all outcomes to eliminate selection bias. Furthermore, collaborative efforts may define evidence-based immunotherapy protocols and determine whether early and aggressive immunotherapy can modify the disease trajectory sufficiently to exclude surgical intervention. Finally, multidisciplinary care remains essential to optimize long-term outcomes and manage comorbidities.

## Data availability

The data that support the findings of this study are available from the corresponding author upon reasonable request.

## Acknowledgments

We are grateful to the patients and their families for their participation. We thank Associazione Paolo Zorzi for supporting A.B. and G.S.C. with the EPICARE 2024-2026 grant.

Italian Epilepsy Surgery Study Group: Villani Flavio, Battaglia Domenica, Cesaroni Elisabetta, Consales Alessandro, De Benedictis Alessandro, Noris Alice, Pugnaghi Matteo.

## ABBREVIATION

antibodies targeting the 65-kDa isoform of glutamic acid decarboxylase: (GAD65-Ab)
temporal lobe epilepsy: (TLE)
patient-available: (PA)
hippocampal sclerosis: (HS)
Italian League Against Epilepsy: (LICE)

