## Supplementary Material 1 for "Mapping the role of GAD65-antibodies in temporal lobe epilepsy surgery: a systematic review and multicenter Italian cohort"

**FULL SEARCH STRINGS FOR EACH DATABASE**

**PubMed (MEDLINE)**

(epilep*[tiab] OR seizure*[tiab] OR "Epilepsy"[MeSH] OR "Seizures"[MeSH]) AND (GAD65[tiab] OR "glutamic acid decarboxylase"[tiab] OR "GAD-Ab"[tiab] OR "Anti-GAD"[tiab] OR musicogenic[tiab] OR "autoimmune encephalitis associated epilepsy"[tiab] OR GAD[tiab] OR "Glutamate Decarboxylase"[MeSH]) AND (surgery[tiab] OR surgical[tiab] OR neurosurgery[tiab] OR resection[tiab] OR lobectomy[tiab] OR cortectomy[tiab] OR "amygdalo-hippocampectomy"[tiab] OR "amygdalohippocampectomy"[tiab] OR "Surgical treatment"[tiab] OR "General Surgery"[MeSH] OR "Neurosurgical Procedures"[MeSH])

**Scopus/Embase**

TITLE-ABS-KEY((epilep* OR seizure*) AND (gad65 OR "glutamic acid decarboxylase" OR "gad-ab" OR "anti-gad" OR musicogenic OR "autoimmune encephalitis associated epilepsy" OR gad) AND (surgery OR surgical OR neurosurgery OR resection OR lobectomy OR cortectomy OR "amygdalo-hippocampectomy" OR "amygdalohippocampectomy" OR "surgical treatment"))

**Web of Science (Core Collection)**

TS=((epilep* OR seizure*) AND (gad65 OR "glutamic acid decarboxylase" OR "gad-ab" OR "anti-gad" OR musicogenic OR "autoimmune encephalitis associated epilepsy" OR gad) AND (surgery OR surgical OR neurosurgery OR resection OR lobectomy OR cortectomy OR "amygdalo-hippocampectomy" OR "amygdalohippocampectomy" OR "surgical treatment"))

**Google Scholar**

"anti-GAD" (epilepsy OR seizure) ("epilepsy surgery" OR "resective surgery" OR "seizure outcome" OR "Engel class")

**PRISMA 2020 flow diagram for new systematic reviews which included searches of databases and registers only**

**Identification of studies via databases and registers**

Records removed *before screening*:

Duplicate records removed

(n = 376)

Records removed for other reasons (n = 0)

Records identified from:

Databases (n = 753)

- MEDLINE (n = 82)

- Embase (n = 157)

- WOS (n = 86)

- Scopus (n = 113)

- Google Scholar (n = 315)

Registers (n = 0)

**Identification**

Records screened

(n = 493)

Records excluded

(n = 0)

Reports sought for retrieval

(n = 493)

Reports not retrieved

(n = 14)

**Screening**

Reports assessed for eligibility

(n = 479)

Reports excluded based on inclusion criteria:

Title and abstract (n = 392)

Full text (n = 60)

Studies included in review

(n = 28)

Reports of included studies

(n = 84)

Reports included through citation forward/backward tracking

(n = 1)

**Included**

*From:*  Page MJ, McKenzie JE, Bossuyt PM, Boutron I, Hoffmann TC, Mulrow CD, et al. The PRISMA 2020 statement: an updated guideline for reporting systematic reviews. BMJ 2021;372:n71. doi: 10.1136/bmj.n71

For more information, visit: <http://www.prisma-statement.org/>
